# Psychometric testing of the Swedish versions of the Student Satisfaction and Self-Confidence in Learning Scale, Simulation Design Scale and the Educational Practices Questionnaire

**DOI:** 10.64898/2026.12.18.26370836

**Authors:** A. Sterner, O. Svensson, H. Andersson, R. Sköld, W. Kauppi

**Affiliations:** Faculty of Caring Science, Work Life and Social Welfare, University of Borås, Borås, Sweden; PreHospen-Centre for Prehospital Research, University of Borås, Borås, Sweden; University of Borås, Department of Educational Work, Borås, Sweden; University of Gothenburg, The Linnaeus Centre for Marine Evolutionary Biology, Gothenburg, Sweden

**Keywords:** Simulation-based learning, Nursing education, Psychometric evaluation, Confirmatory factor analysis, Cross-cultural adaptation, Instrument validation

## Abstract

**Introduction:** Simulation-based learning is widely used in nursing education, but valid and culturally adapted instruments are needed to evaluate students’ experiences of learning outcomes, simulation design, and educational practices. This study aimed to translate, culturally adapt, and psychometrically test the Swedish versions of the Student Satisfaction and Self-Confidence in Learning Scale (SCLS), the Simulation Design Scale (SDS), and the Educational Practices Questionnaire (EPQ) among undergraduate nursing students.

**Materials and methods:** The instruments were translated and culturally adapted according to World Health Organization guidance, including forward translation, expert panel review, back-translation, and pre-testing through cognitive interviewing. Psychometric testing was conducted among undergraduate nursing students in southwest Sweden who had participated in digital simulation, high-fidelity manikin simulation, or actor-based scenarios. In total, 410 students were included. Confirmatory factor analyses were performed using a predefined workflow, including item diagnostics, model refinement, ordinal sensitivity analyses, and assessment of reliability, convergent validity, and discriminant validity.

**Results:** The analyses provided partial support for the proposed factor structures of the three instruments, with variation in model fit and psychometric properties. For the SCLS, Item 13 was removed because of weak psychometric performance, resulting in a final two-factor model with improved fit and good reliability, although discriminant validity between Satisfaction and Self-confidence was limited. The SDS retained its five-factor structure and all 20 items, but showed limitations in model fit, reliability and convergent validity for some subscales, as well as overlap between certain factors. The EPQ retained its four-factor structure and all 16 items, with comparatively better model fit than the SDS and good reliability for Active Learning and Learning Diversity, although discriminant validity was limited for some factors.

**Conclusions:** The findings provide initial psychometric evidence for the Swedish versions of the SCLS, SDS, and EPQ for evaluating simulation-based learning among undergraduate nursing students, although limitations in model fit and discriminant validity warrant cautious interpretation of some subscales. The results also highlight the importance of considering educational and cultural context when interpreting individual items. Further validation in other educational settings is recommended.

## Introduction

Simulation-based learning (SBL) has become a central component of contemporary nursing curricula worldwide, offering structured opportunities for students to bridge the gap between theoretical knowledge and clinical practice [1]. Through interactive scenarios, SBL enables nursing students to apply knowledge, develop clinical skills, and strengthen their professional identity, thereby promoting both learning and patient safety. It also allows students to make mistakes without risk of harm and to receive immediate feedback, which can enhance competence, self-confidence, and knowledge retention [2]. Compared with traditional teaching methods, SBL has been associated with improved cognitive, affective, and psychomotor learning outcomes, including clinical judgment, problem solving, critical thinking, skill acquisition, and learning satisfaction [3]. SBL comprises a range of formats, including such as digital simulation, high-fidelity simulation, and actor-based role play scenarios. These formats may differ in how learning experiences are structured, making them relevant contexts for evaluating simulation design, educational practices, and learning outcomes [4].

To ensure high-quality SBL, effective educational practices are needed. Three widely used simulation evaluation instruments are linked to the National League for Nursing (NLN)/Jeffries Simulation Framework: the Student Satisfaction and Self-Confidence in Learning Scale (SCLS), the Simulation Design Scale (SDS), and the Educational Practices Questionnaire (EPQ) [5–7]. These instruments have been translated and examined to varying degrees across several languages and educational contexts [8–20]. Together, they capture key dimensions of SBL, including learning outcomes, simulation design, and educational practices [5, 7].

Despite their widespread use, the extent and rigor of psychometric evaluation vary across cultural and institutional contexts. Previous studies have reported differences in translation processes and validation outcomes, including inconsistencies in item–factor alignment, which highlight the importance of systematic cultural adaptation [8–15, 17–20]. This is particularly relevant in the Swedish context, where SBL is well established in nursing education but culturally adapted and psychometrically validated evaluation instruments remain limited. Without such tools, there is a risk that evaluations may not fully reflect students’ experiences of key learning processes such as active engagement, collaboration, and reflective practice [21]. Therefore, the present study aimed to translate, culturally adapt, and validate the three instruments-the SCLS, SDS, and EPQ-for use among Swedish undergraduate nursing students.

## Materials and Methods

### Study design, participants and setting

This study was conducted within a nursing education program in southwest of Sweden during 2023 and 2024. Participants in this study were undergraduate nursing students in semester three and semester five. Nursing education in Sweden spans three years and grants students 180 credits in the European Credit Transfer System, qualifying them at the bachelor’s level.

The aim was to translate, culturally adapt, and validate the three instruments-the SCLS, SDS, and EPQ- for use among Swedish undergraduate nursing students. To establish the reliability and validity of the instruments, the adaptation and validation process was conducted in two distinct phases:

### Phase 1: Translation process

Language equivalence of the scales was ensured by using the World Health Organization (WHO) guidelines on translation[22]. The process involved the following steps: forward translation, expert panel review and back-translation, pre-testing with cognitive interviewing, and development of the final version.

The process of translation and back-translation process consisted of the following steps:

1. A professional translator with experience in healthcare research and instrument development, conducted the forward translation of the instruments into Swedish.
2. A bilingual expert panel was assigned to identify discrepancies between the forward translation and the original versions. The expert panel composed of six registered nurses with extensive experience of teaching and learning in nursing education both undergraduate and postgraduate levels in the fields of critical care, emergency nursing and pre-hospital care. Among the experts, four held a PhD, one was a doctoral student, and one held an MSc degree. In this process the original translator was invited. The result of this iterative process produced complete translated versions of the questionnaires in Swedish.
3. Back-translation was then conducted using the translated versions of the questionnaires. A second professional translator also experienced in healthcare research and instrument development conducted this process. The emphasis in the back-translation was on conceptual and cultural equivalence and not linguistic equivalence. This resulted in some discrepancies which the translator lifted. Therefore, the bilingual expert panel discussed the issues raised until a consensus was reached between the translators and expert panel.

During the linguistic review of the instruments, it was essential to ensure that they were tailored to the context of university students. This consideration arises from the fact that concepts and terminology vary between, for instance, skills development simulations conducted in clinical settings and those designed for students. In the latter context, the primary focus must be placed on learning objectives, with the term student being more appropriate than participant. Similarly, the term teacher should be employed in preference to instructor.

### Pre-testing and cognitive interviewing

The translated version was tested through cognitive interviewing [23]. Participants were identified and recruited at the clinical training center on campus. Five undergraduate nursing students and five postgraduate nursing specialist students, both men and women, participated. Each student completed the scales privately together with a teacher and reflected on the questions and their answers. Notes were taken summarizing the reflections and the students’ conclusion of the scale usability in simulation education. No amendments or revisions were made following these tests. The original instrument and the Swedish translated version are provided in Supporting File 1.

### Phase 2: Validation and psychometric testing

Validation study data collection for evaluation of the psychometric properties was undertaken between 2023 and 2024. All nursing students who participated in one of the three specific simulation scenarios at the university clinical training center were invited to participate. A brief description of the scenarios is presented below.

The SCLS was applied during a digital simulation scenario conducted in the fifth semester. The simulation employed the digital interactive program Body Interact® [24] and included four patient cases. The students performed structured patient assessments using the A-E algorithm [25], discussed their findings in small groups, completed a patient evaluation using the standardized National Early Warning Score (NEWS2) [26], and finally reported the patient using the SBAR (Situation, Background, Assessment, and Recommendation) communication technique [27].

The SDS was applied during a fifth-semester simulation in which students interacted with a humanlike simulator manikin. The simulation aimed to enhance students’ ability to collaborate effectively in acute care situations, with a particular focus on five Crisis Resource Management (CRM) principles [28]: situational awareness, leadership, decision-making, task management, and teamwork. Following theoretical preparation and group discussions, students participated in six simulation scenarios involving both adult and paediatric cases. Each simulation was followed by a structured debriefing that emphasized reflection, feedback, and the application of CRM principles.

The EPQ was administered during simulation sessions involving trained actors, all of whom were university faculty members portraying patients. The third-semester simulation aimed to enhance students’ understanding of how admission interviews are adapted to different healthcare settings and patient needs. Three patient care scenarios were conducted: acute kidney failure in the emergency department, home care, and care in a dialysis clinic.

After preparatory lectures and films, students conducted and observed interviews, followed by debriefing sessions emphasizing communication differences and reflective learning.

After each of these sessions the questionnaires (SCLS, SDS, and EPQ) were distributed to the students in a paper–pencil version for voluntary participation. A total of 421 students completed the questionnaires. Of these, six were excluded due to lack of written informed consent, and five had answered only the background questions, resulting in a final sample of 410 students (SCLS, n = 135; SDS, n = 111; EPQ, n = 164) included in the analyses. Of these, 85.9% were women, 13.7% were men, and 0.5% selected another gender category. The mean age was 28.3 years (SD = 7.1), and 84.4% reported having worked in healthcare before or during their nursing education.

### Data analysis

Confirmatory Factor Analyses (CFA) were conducted following a predefined analytic workflow that included data diagnostics, inspection of item response distributions, examination of inter-item correlations, estimation of baseline CFA models, predefined criteria for item evaluation and model refinement, ordinal sensitivity analyses, and assessment of reliability and validity [29], see supporting file 2. The workflow was applied consistently across the three instruments.

All analyses were conducted in R version 4.6.2 [30]. Structural equation models were estimated using the lavaan package version 0.7-3 [31–33], and data preparation were performed using base R. Model-based reliability was assessed using McDonald’s omega (ω) [29, 34], calculated directly from the estimated CFA parameters while accounting for the residual covariances specified in the final models.

Item responses were coded on a five-point Likert scale ranging from 1 to 5. Blank responses were treated as missing values. Missing data were handled using Full Information Maximum Likelihood (FIML) for the primary CFA models [31, 35] and pairwise available observations for the ordinal sensitivity analyses.

The primary estimator was Maximum Likelihood with Robust standard errors (MLR), implemented in lavaan [31, 32]. This estimator provides robust standard errors and fit statistics under moderate deviations from multivariate normality while allowing the use of FIML for missing data [31, 35, 36]. The estimator choice was prespecified and was not determined on the basis of model fit (supporting file 2).

Prior to CFA estimation, diagnostic checks were conducted to evaluate potential item functioning issues. These diagnostics included inspection of item-level missingness, response distributions, and sparsity of response categories. Inter-item associations were examined using Pearson correlations calculated with pairwise complete observations.

Model fit was evaluated using the Comparative Fit Index (CFI), Tucker–Lewis Index (TLI), root Mean Square Error of Approximation (RMSEA), and Standardized Root Mean square Residual (SRMR) [29]. Robust fit indices were reported for the primary MLR models, whereas scaled fit indices were reported for the ordinal WLSMV models. Model evaluation considered both statistical fit and conceptual interpretability.

### Item evaluation procedure

Items were evaluated using predefined statistical and substantive criteria, in line with recommendations that item retention and removal in scale validation should be based on a priori criteria, local model diagnostics, and conceptual justification rather than improvement in model fit alone [29]. The criteria included very low standardized factor loadings, minimal explained variance, consistently weak inter-item correlations, and inadmissible model solutions. When an item met these statistical criteria, a conceptual review of the item content was conducted before any removal decision was made. All item evaluation decisions were documented in an Item Removal Decision Log provided in the supporting file 2

### Model refinement procedure

Model refinements were restricted to within-factor residual covariances and were implemented only when supported by clear conceptual or linguistic justification, in line with recommended practice for theoretically justified model respecification in CFA [29]. Cross-loadings and cross-factor residual correlations were not introduced. Candidate modifications were evaluated using predefined conceptual criteria and documented in a Residual Covariance Decision Log provided in the supporting file 2. To limit model complexity and reduce the risk of overfitting, a maximum of two residual covariances was permitted per model.

### Ordinal sensitivity analysis

Because the questionnaire items were measured using Likert-type response scales, ordinal CFA models were estimated using the weighted least squares mean- and variance-adjusted estimation (WLSMV) as sensitivity analyses [29]. All three instruments were analysed using their original response categories, without category collapsing, and pairwise available observations for missing data. The ordinal models retained the factor structures and residual covariances specified in the final primary MLR models.

### Reliability and validity assessment

Internal consistency was assessed using model-based McDonald’s omega (ω) [29, 34]. Omega was calculated for each subscale as the proportion of variance in the unit-weighted composite attributable to its intended latent factor, accounting for residual covariances specified in the final CFA models. Convergent validity was evaluated using Average Variance Extracted (AVE), calculated from standardized factor loadings and residual variances. Discriminant validity was evaluated using the Fornell–Larcker criterion, comparing the square root of AVE with latent factor correlations [37]. Item-level descriptive statistics were also calculated for each instrument.

### Reproducibility and supplementary materials

The original English questionnaires and the Swedish translations are available in the supporting file 1. Supporting file 2 contains detailed CFA diagnostics, model comparisons, ordinal sensitivity analyses, reliability and validity estimates, and documentation of model refinement decisions. The datasets and R scripts required to reproduce the analyses are publicly available through Figshare (doi: 10.6084/m9.figshare.35131585.v1)[38]. Demographic variables (gender and age) and previous experience were excluded from the publicly available datasets to minimise the risk of participant identification. These variables were not used in the CFA, and their removal does not affect the reproducibility of the reported results.

### Ethical considerations

The study was conducted in accordance with the ethical principles outlined in the Declaration of Helsinki [39]. Under Swedish law, the Swedish Code of Statutes (Ethical Review of Research Involving Humans -SFS 2003:460) [40] formal ethical approval was not considered mandatory for this study, as the research involved voluntary questionnaire-based evaluations of educational simulation activities and did not involve the collection of sensitive personal data or interventions requiring ethical review.

Prior to participation, all students were fully informed about the aims and nature of the study, and written informed consent was obtained from each participant. In addition, the study was reviewed and approved by the dean of the faculty. Permission to translate, culturally adapt, and validate the instruments was obtained in accordance with the conditions stated on the National League for Nursing (NLN) website [5].

## Results

### Demographic characteristics

The analytical sample comprised 410 students (SCLS, n = 135; SDS, n = 111; EPQ, n = 164). The mean age was 28.3 years (SD = 7.1; median = 26; range = 19–54). Of the students, 85.9% were female, 13.7% male, and 0.5% reported another gender.

### General results

Confirmatory factor analyses were conducted for the three instruments following the predefined analytic workflow. Diagnostic analyses were used to evaluate item functioning and model specification prior to estimation of the primary CFA models. Where necessary, item removal and limited model refinements were implemented in accordance with the predefined decision rules described in the Methods section. Standardized factor structures for the final models are illustrated in Figure 1. Inter-item correlation matrices are shown in Figure 2, and latent factor correlation matrices are presented in Figure 3.

**Figure 1.**
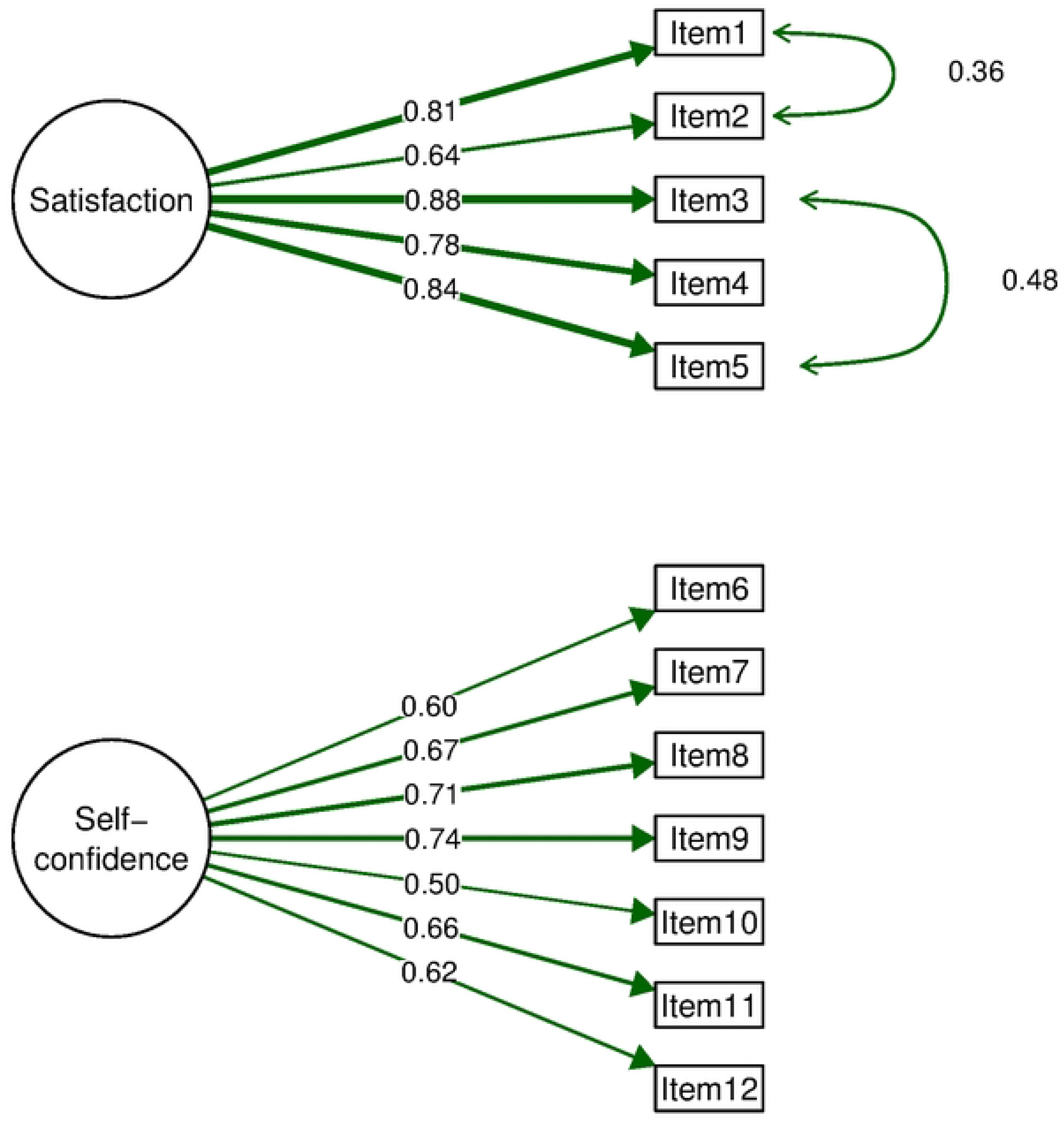
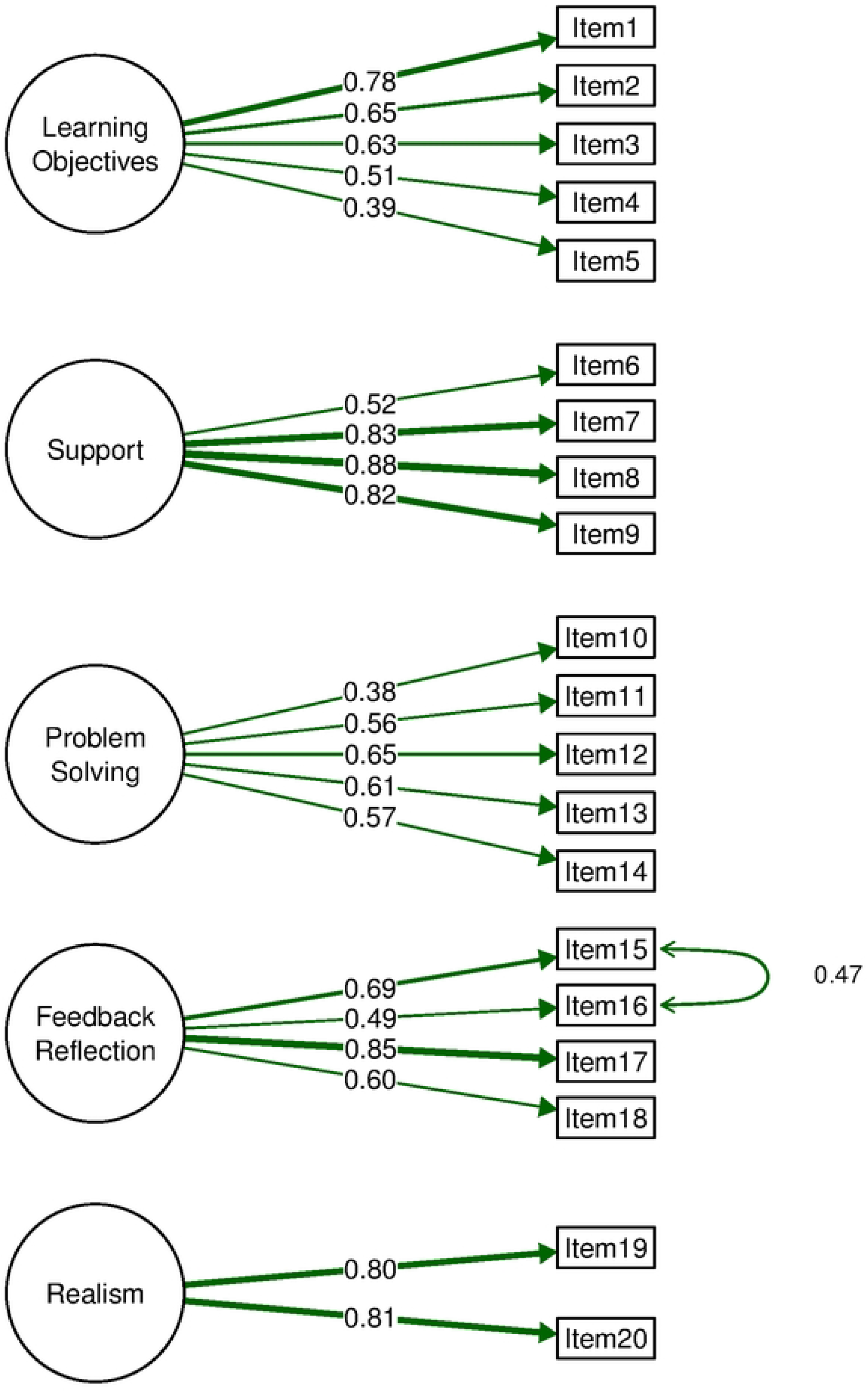
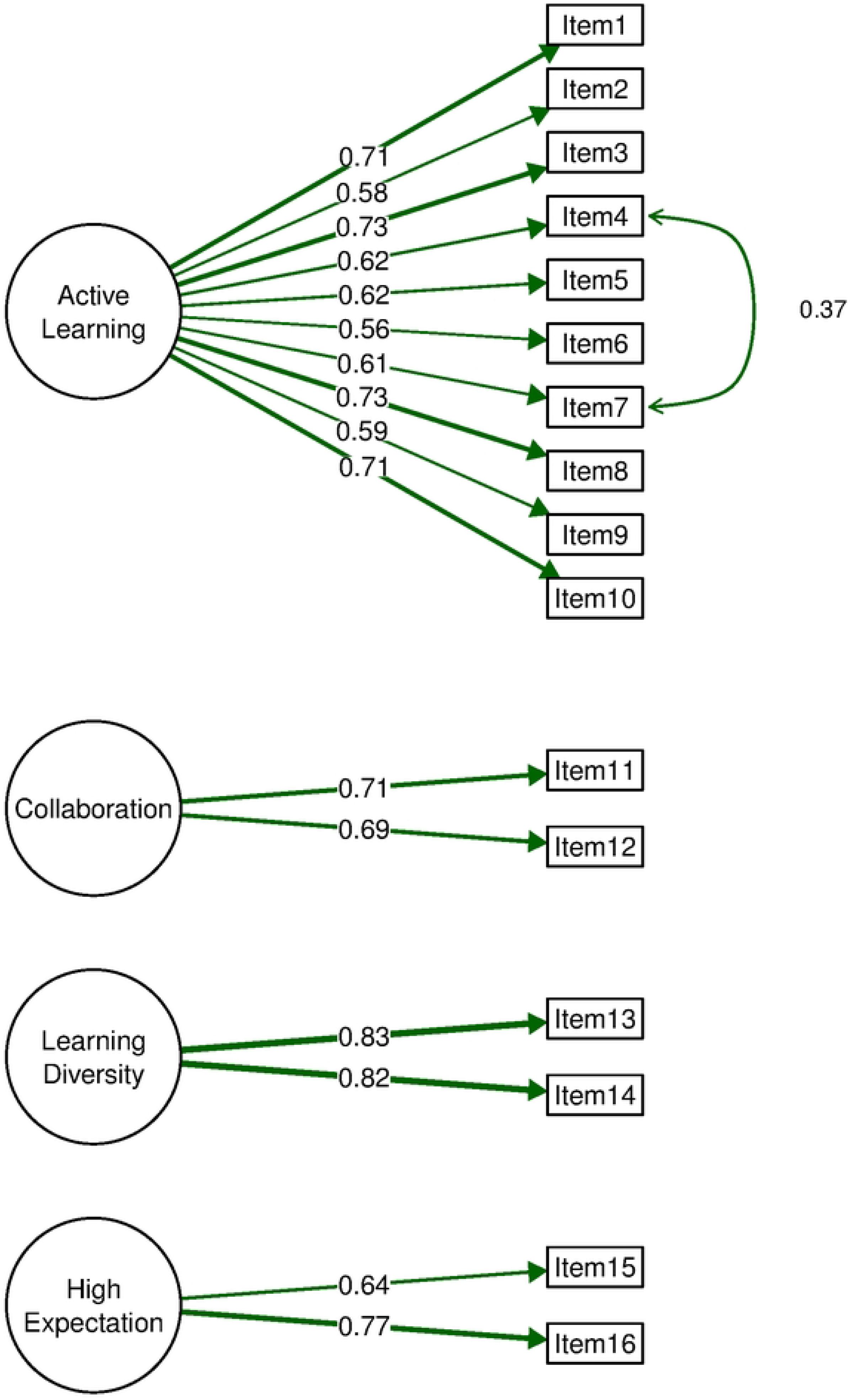
Confirmatory factor analysis path diagrams for (a) SCLS, (b) SDS, and (c) EPQ. Standardised factor loadings and retained residual covariances are shown. Arrow thickness reflects the magnitude of the standardised loadings. Latent factor correlations are presented separately in Figure 3.

**Figure 2.**
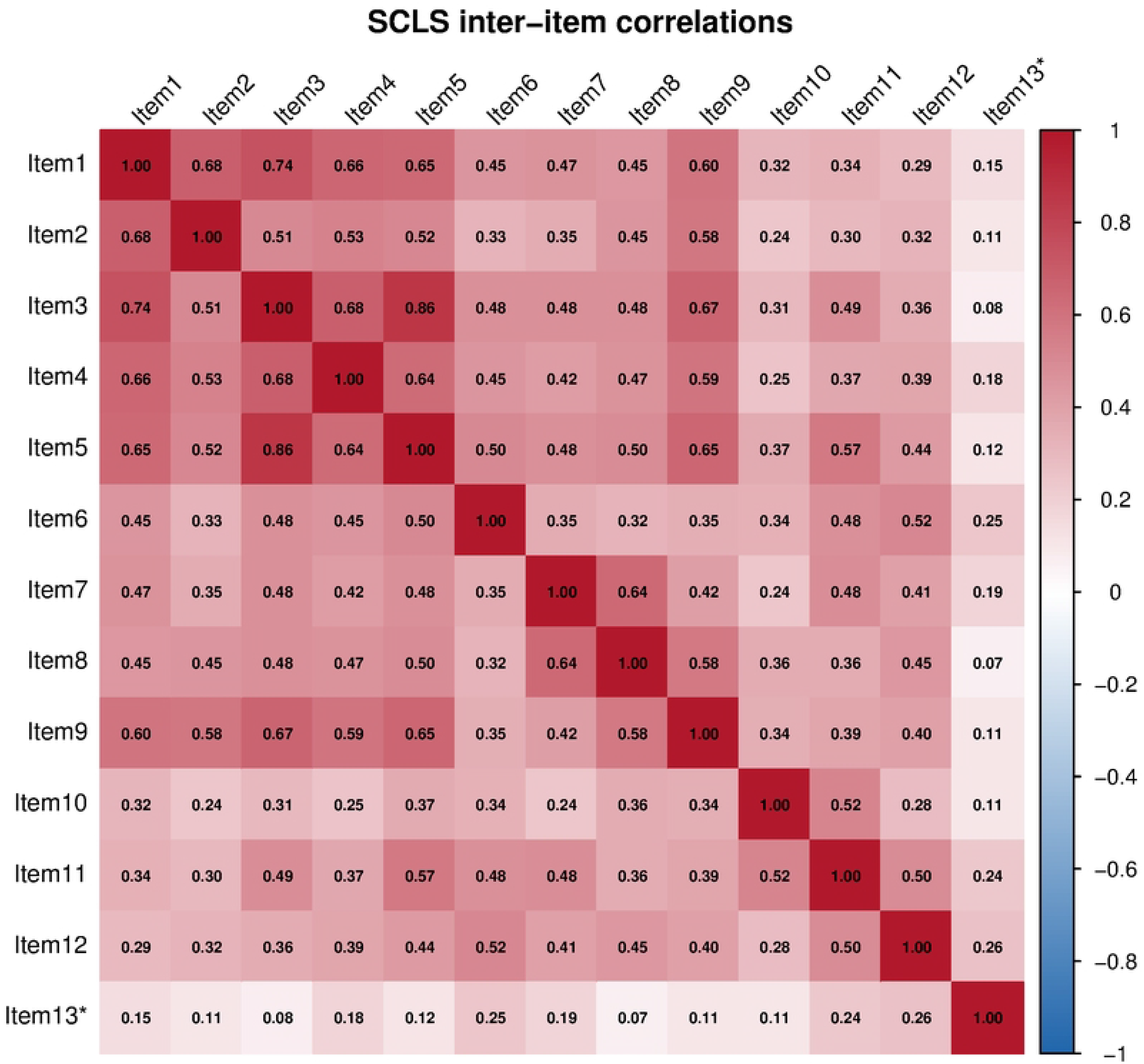
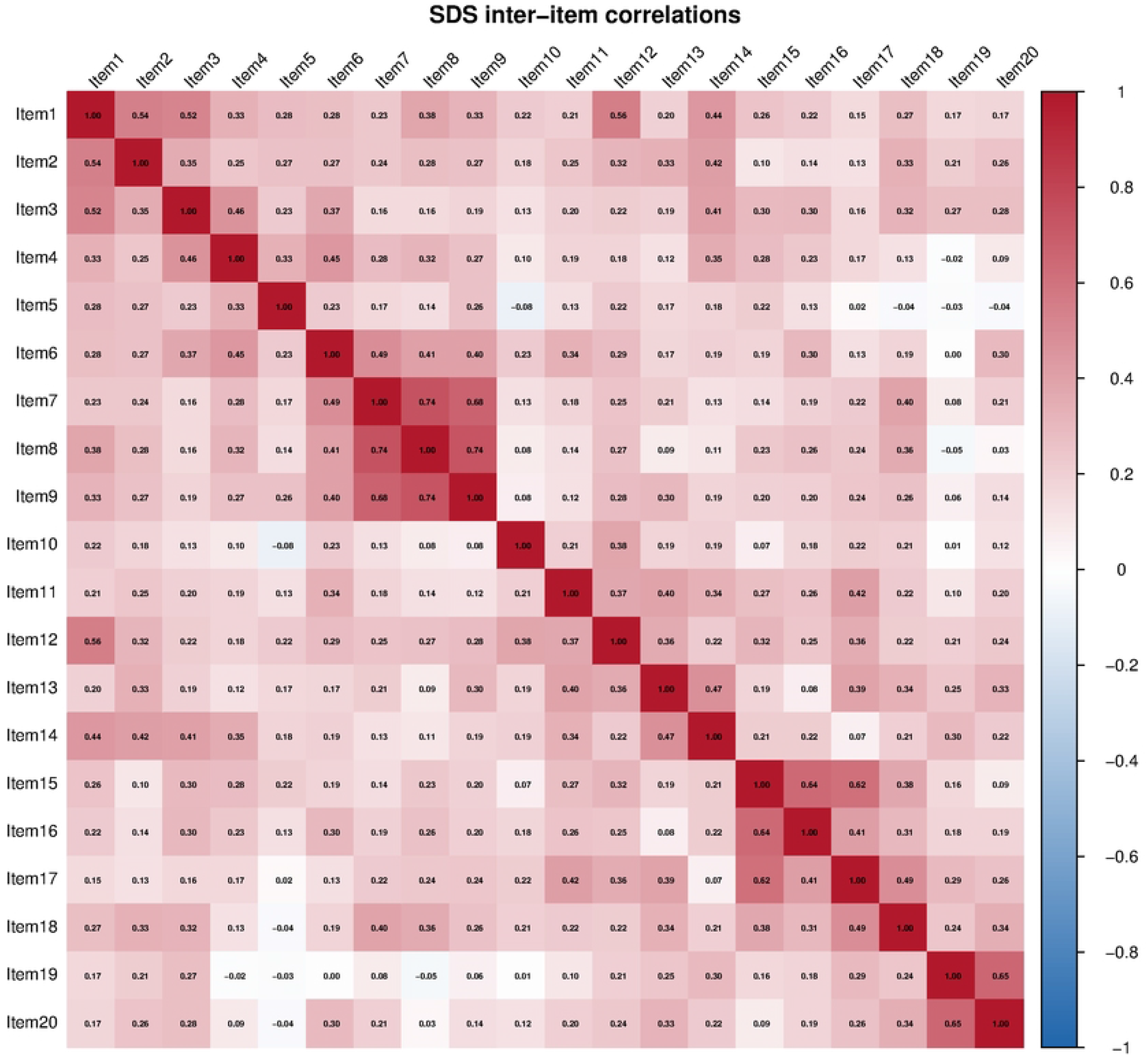
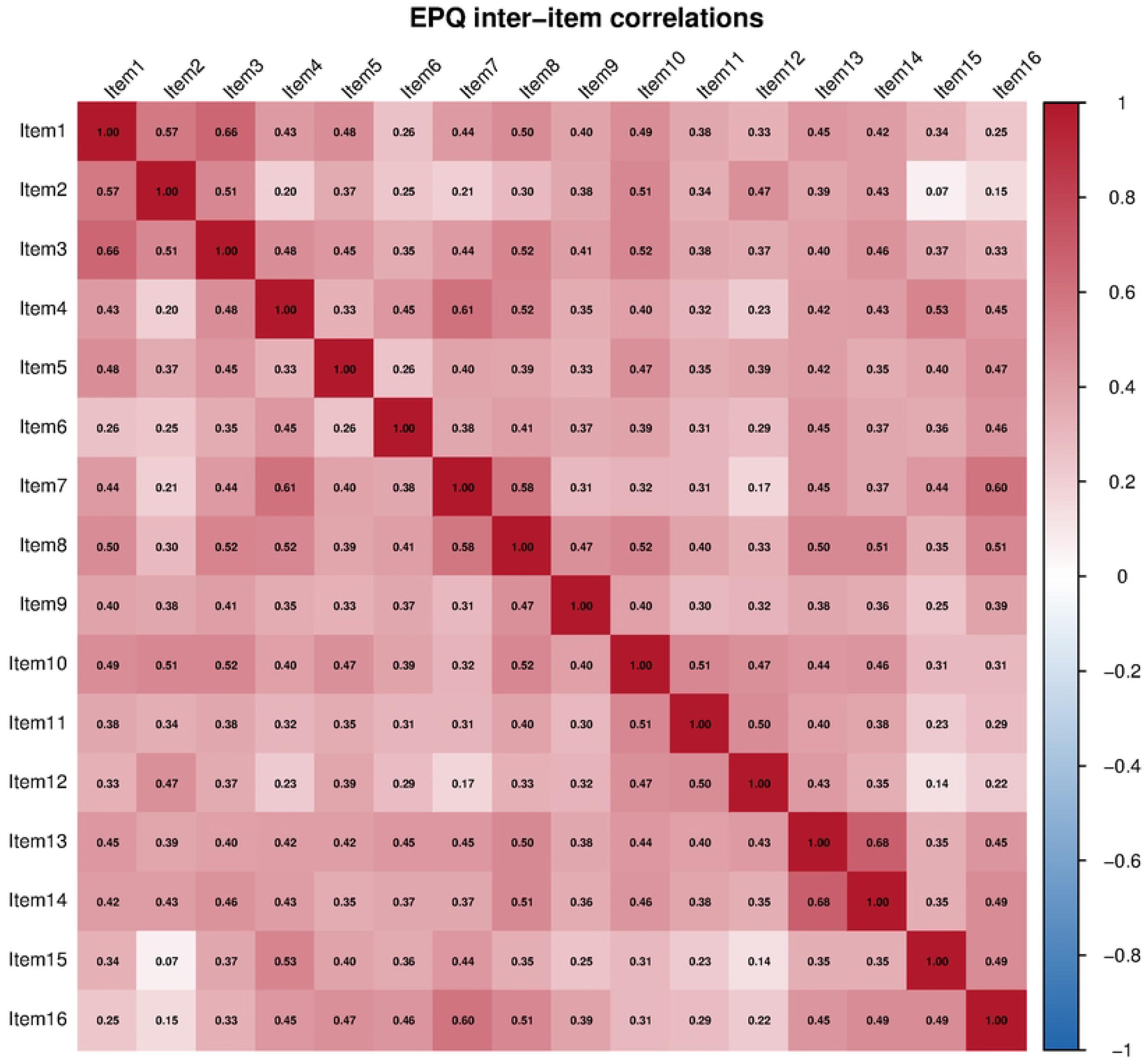
Inter-item Pearson correlation heatmaps for (a) SCLS, (b) SDS, and (c) EPQ. Correlations were calculated using pairwise complete observations. *Item 13 was excluded from the final SCLS CFA model.

**Figure 3.**
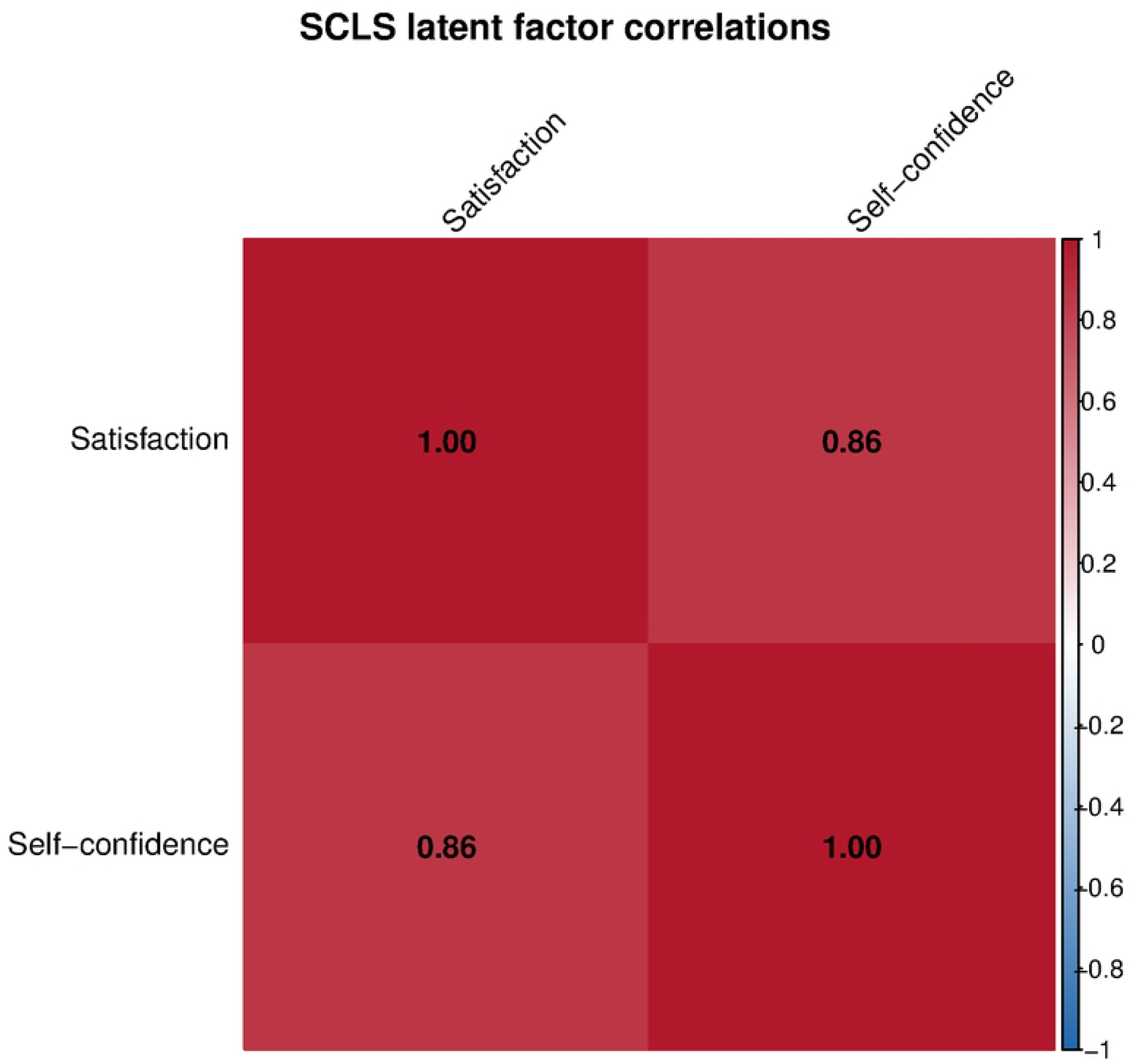
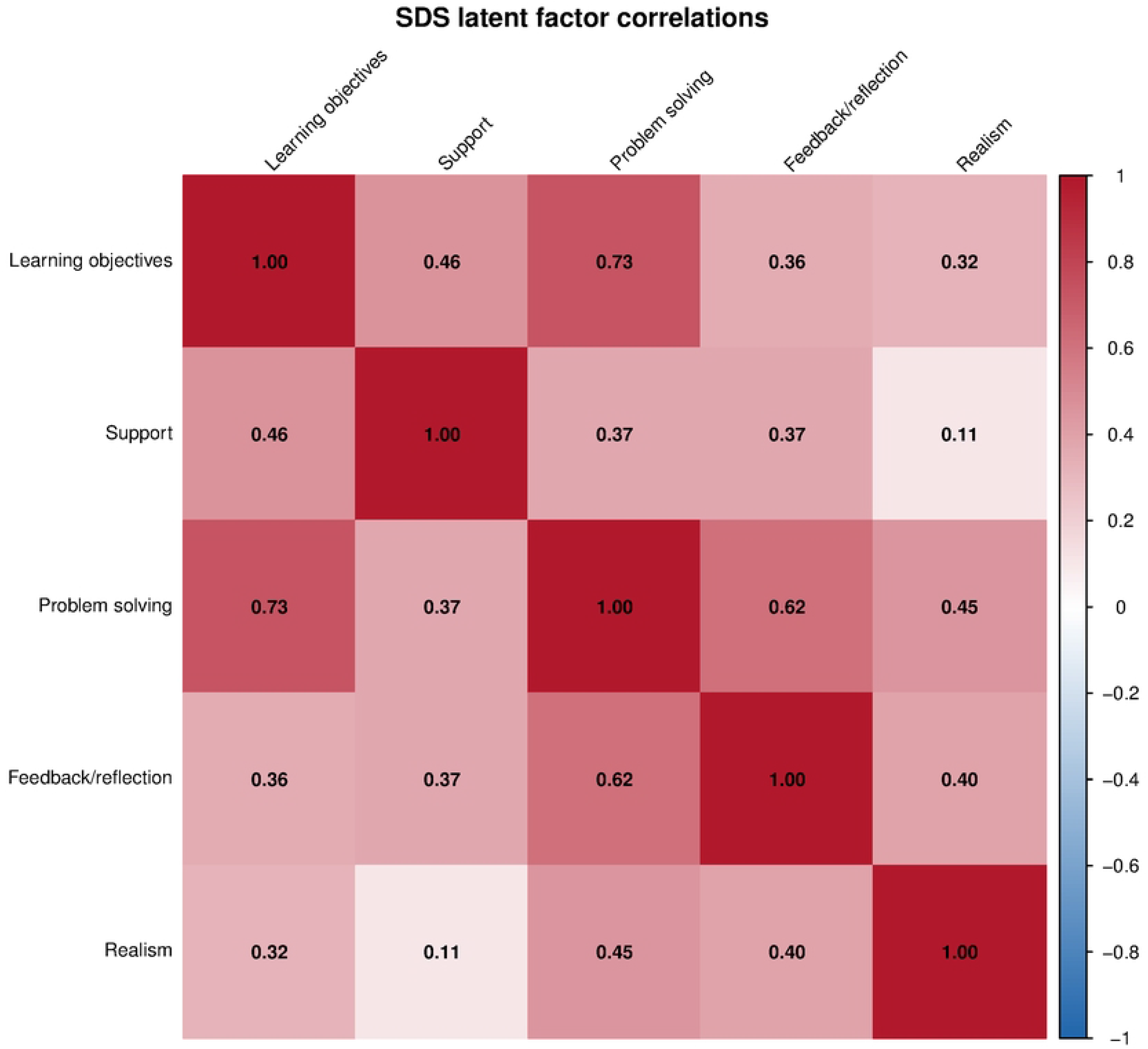
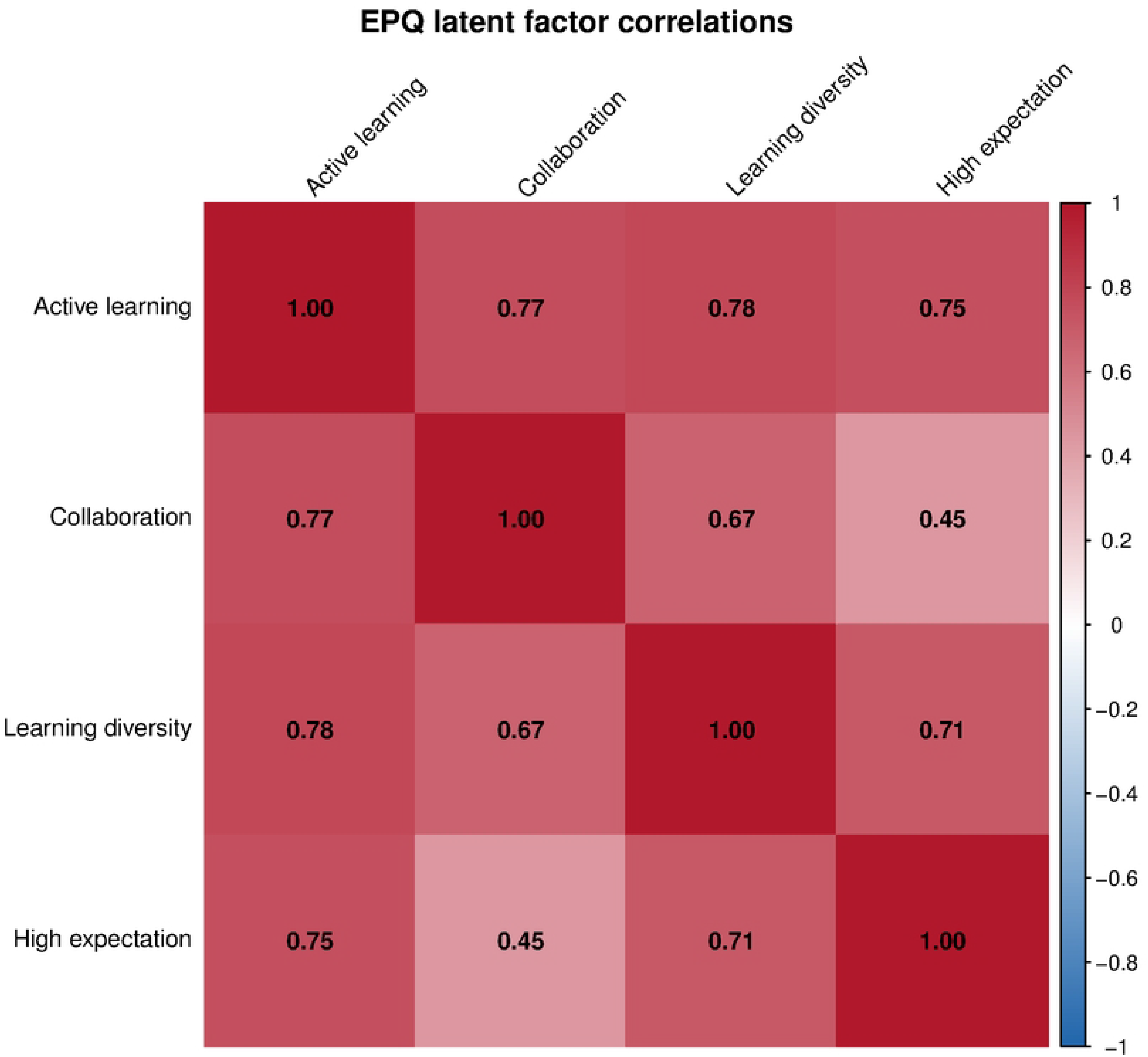
Latent factor correlation heatmaps for (a) SCLS, (b) SDS, and (c) EPQ, based on the final CFA models estimated using MLR. All panels use the same colour scale (−1 to +1).

Model fit indices for the final CFA models of all three instruments are presented in Table 1. Standardized factor loading ranges, model-based reliability estimates, and average variance extracted are summarized in Table 2. Detailed diagnostics, model comparisons, and model refinement decisions are provided in Supporting file 2.

**Table 1.** Confirmatory factor analysis model fit for the three instruments.

| Instrument | Model | χ<sup>2</sup> (df) | Robust CFI | Robust TLI | Robust RMSEA | SRMR |
|---|---|---|---|---|---|---|
| SCLS | SCLS_X2 | 108.34 (51) | 0.916 | 0.892 | 0.105 | 0.062 |
| SDS | SDS_X2 | 277.59 (159) | 0.853 | 0.824 | 0.081 | 0.084 |
| EPQ | EPQ_X2 | 194.54 (97) | 0.902 | 0.879 | 0.082 | 0.067 |

**Table 2.** Factor loadings, reliability and convergent validity.

| Instrument | Factor | Items | Standardized loading range | Omega (ω) | AVE |
|---|---|---|---|---|---|
| SCLS | Satisfaction | 1–5 | 0.636–0.878 | 0.869 | 0.631 |
| SCLS | Self-confidence | 6–12 | 0.503–0.740 | 0.832 | 0.419 |
| SDS | Learning Objectives/Information | 1–5 | 0.394–0.784 | 0.735 | 0.371 |
| SDS | Support | 6–9 | 0.517–0.883 | 0.856 | 0.603 |
| SDS | Problem Solving | 10–14 | 0.379–0.650 | 0.689 | 0.316 |
| SDS | Feedback/Reflection | 15–18 | 0.491–0.853 | 0.690 | 0.450 |
| SDS | Realism | 19–20 | 0.804–0.813 | 0.787 | 0.654 |
| EPQ | Active Learning | 1–10 | 0.56–0.73 | 0.854 | 0.422 |
| EPQ | Collaboration | 11–12 | 0.69–0.71 | 0.662 | 0.495 |
| EPQ | High Expectation | 15–16 | 0.64–0.77 | 0.657 | 0.501 |
| EPQ | Learning Diversity | 13–14 | 0.82–0.83 | 0.809 | 0.680 |

### SCLS

#### Diagnostic analyses

The initial one-factor diagnostic CFA model (Franklin et al 2014, Supplementary file 2, Table S3) including all 13 items demonstrated poor fit (robust CFI = 0.838, robust TLI = 0.805, robust RMSEA = 0.130, SRMR = 0.074).

Inspection of standardized loadings, explained variance, and inter-item correlations indicated that Item13 did not function adequately within the measurement model. The item showed a very low standardized loading (0.181), minimal explained variance (R² = 0.033), and consistently weak inter-item correlations with the other 12 items (Figure 2a). Based on the predefined item evaluation criteria and a conceptual review indicating misalignment with the latent construct, Item13 was removed prior to estimation of the primary model. The evaluation and removal of Item 13 are documented in Supporting file 2 (Tables S1–S2).

#### Final model

The final CFA model included 12 items and two correlated latent factors, representing Satisfaction and Self-confidence. Two within-factor residual covariances were included following the predefined modification rules. The covariance between Item3 and Item5 reflects shared wording referring to the instructor’s conduct during the simulation, whereas the covariance between Item1 and Item2 reflects linguistic redundancy introduced in the Swedish translation. All evaluated modification candidates and the rationale for accepted and rejected modifications are documented in supporting file 2 (Table S16).

The model demonstrated improved fit, although RMSEA remained high (0.105; Table 1). Standardized factor loadings were moderate to high across both factors (Table 2; Figure 1). The latent correlation between Satisfaction and Self-confidence was high (r = 0.864), indicating that the two factors were closely related (Figure 3).

#### Ordinal sensitivity analysis

The ordinal CFA model estimated using WLSMV converged without category collapsing and retained the same two-factor structure. Standardized loadings and structural parameters were broadly consistent with the primary MLR model (Supporting file 2, Table S4). However, near-zero eigenvalues in the parameter covariance matrix indicate that the ordinal estimates should be interpreted with caution.

#### Reliability and validity

Both factors demonstrated good model-based reliability based on McDonald’s omega (Table 2). Convergent validity was supported for Satisfaction (AVE = 0.631), whereas Self-confidence showed lower average variance extracted (AVE = 0.419). Discriminant validity assessed using the Fornell–Larcker criterion was not satisfied because the latent factor correlation (r = 0.864) exceeded the square roots of the AVE values for both factors (√AVE = 0.794 and 0.647), indicating substantial overlap between Satisfaction and Self-confidence (Supporting file 2, Table S5).

### SDS

#### Diagnostic analyses

The baseline five-factor CFA model [15] (Supporting file 2, Tables S6-S7) including all 20 items demonstrated suboptimal but interpretable fit (robust CFI = 0.831, robust TLI = 0.800, robust RMSEA = 0.086, SRMR = 0.084). All items loaded significantly on their intended factors, and no inadmissible solutions were observed. No items met the predefined criteria for removal.

Inspection of modification indices indicated localized misfit within the Feedback/Reflection factor between Item15 and Item16 (Supporting file 2, Table S16). Given the strong conceptual and linguistic overlap between these items, a within-factor residual covariance was included in the final model.

#### Final model

The final CFA model retained the five-factor structure and all 20 items. The inclusion of the residual covariance between Item15 and Item16 resulted in improved model fit (robust CFI = 0.853, robust TLI = 0.824, robust RMSEA = 0.081, SRMR = 0.084; Table 1).

Standardized factor loadings were moderate to high across all factors (Table 2; Figure 1). Latent factor correlations ranged from 0.107 to 0.735, indicating considerable variation in the relationships between constructs (Figure 3).

#### Ordinal sensitivity analysis

The ordinal CFA model estimated using WLSMV converged using the original response categories and retained the five-factor structure. The scaled fit indices were CFI = 0.967, TLI = 0.960, RMSEA = 0.055, and SRMR = 0.106 (Supporting file 2, Table S9). Although the comparative fit indices were favourable, the elevated SRMR indicated residual misfit.

#### Reliability and validity

Model-based reliability varied across the five subscales, with McDonald’s omega ranging from 0.689 to 0.856 (Table 2). Average variance extracted was below 0.50 for Learning Objectives/Information (0.371), Problem Solving (0.316), and Feedback/Reflection (0.450), indicating limitations in convergent validity. Discriminant validity was supported for several factor comparisons. However, the Fornell–Larcker criterion was not satisfied for the pair Learning Objectives/Information and Problem Solving (r = 0.735), as this correlation exceeded the square roots of the AVE values for both constructs (√AVE = 0.609 and 0.562), indicating substantial overlap between these factors. In addition, the correlation between Feedback/Reflection and Problem Solving (r = 0.620) exceeded the square root of the AVE value for Problem Solving (√AVE = 0.562), suggesting additional overlap involving this factor (Supporting file 2, Table S10).

### EPQ

#### Diagnostic analyses

The baseline four-factor CFA model including all 16 items demonstrated suboptimal fit (robust CFI = 0.885, robust TLI = 0.859, robust RMSEA = 0.089, SRMR = 0.068, Supporting file 2, Tables S11–S12). Inspection of standardized loadings and inter-item correlations did not identify any non-functioning items, and no items met the predefined removal criteria.

#### Final model

The final CFA model retained the four-factor structure and all 16 items. A within-factor residual covariance between Item4 and Item7 was included following the predefined modification rules (Supporting file 2, Table S16).

The model demonstrated improved fit (robust CFI = 0.902, robust TLI = 0.879, robust RMSEA = 0.082, SRMR = 0.067; Table 1). Standardized factor loadings were moderate to high across all factors (Table 2; Figure 1).

Latent factor correlations ranged from 0.45 to 0.78, indicating related constructs (Figure 3).

#### Ordinal sensitivity analysis

The ordinal CFA model estimated using WLSMV converged without collapsing response categories and retained the four-factor structure. The scaled fit indices were CFI = 0.968, TLI = 0.960, RMSEA = 0.070, and SRMR = 0.079 (Supporting file 2, Table S14). However, the parameter covariance matrix was nearly singular, indicating that the ordinal estimates should be interpreted with caution.

#### Reliability and validity

Model-based reliability was highest for Active Learning (ω = 0.854) and Learning Diversity (ω = 0.809), while Collaboration (ω = 0.662) and High Expectation (ω = 0.657) showed lower reliability (Table 2). Average variance extracted ranged from 0.422 for Active Learning to 0.680 for Learning Diversity, indicating variation in convergent validity across factors.

Discriminant validity assessed using the Fornell–Larcker criterion was limited. The square root of the AVE for Active Learning (√AVE = 0.650) was lower than its correlations with all other factors (r = 0.754–0.782), suggesting substantial overlap with the remaining constructs. In addition, the correlations between Active Learning and Collaboration (r = 0.769) and between High Expectation and both Active Learning (r = 0.754) and Learning Diversity (r = 0.714) exceeded the corresponding √AVE values, indicating further violations of the criterion.

## Discussion

The psychometric analyses provided partial support for the proposed factor structures of the SCLS, SDS, and EPQ in Swedish undergraduate nursing education. Factor loadings were generally moderate to strong, although model fit and construct distinctiveness varied across the instruments (Fig. 1a–c).

Although SBL is well established in Swedish nursing education, culturally adapted evaluation instruments remain limited. The present study provides psychometric evidence supporting the use of the Swedish versions of the SCLS, SDS, and EPQ, while also identifying limitations in their measurement properties. This is consistent with previous validation studies showing that the psychometric properties of these instruments may vary across cultural settings [8–20].

Item 13 showed weak psychometric performance and was excluded from the final CFA model, consistent with findings by Franklin et al. [15], who recommended its removal from the original English version. The item was also excluded in a Dutch validation study [18], but retained in Spanish and Arabic adaptations [9, 11].

Item 13 states that instructors should tell students what they need to learn from the simulation activity during class time. In the present context, undergraduate nursing students may have found this statement difficult to interpret because university-level SBL is embedded in a broader pedagogical tradition that emphasises students’ active responsibility for learning, reflection, and lifelong learning. The item may therefore conflict with students’ understanding of their role in higher education, where learning is shaped by a combination of teacher guidance, peer interaction, formative feedback, and self-directed reflection. This contextual mismatch may explain the item’s weak psychometric performance in the Swedish sample. The high correlation between Satisfaction and Self-confidence (r = 0.864) is consistent with previous findings by Franklin et al. [15] and Farrés-Tarafa et al. [9], who reported similarly strong correlations between these factors.

The SDS retained its five-factor structure and all 20 items, providing partial support for the original dimensions in the Swedish context. However, the suboptimal model fit and overlap involving Problem Solving suggest that students may not clearly distinguish this construct from Learning Objectives/Information and Feedback/Reflection. Within SBL, these dimensions are closely interconnected because problem solving is shaped by both clearly communicated objectives and reflective feedback. The SDS may therefore be most informative when its subscales are interpreted as related aspects of simulation design rather than as entirely distinct constructs.

The EPQ retained its original four-factor structure and all 16 items, with the highest reliability estimates observed for Active Learning and Learning Diversity. However, the substantial correlations between several factors suggest limited discriminant validity. Similar challenges in distinguishing between the proposed dimensions have been reported in previous validation studies. For example, Grande et al. [11] identified a three-factor solution in the Arabic version. These findings suggest that the EPQ dimensions may not always represent clearly distinguishable constructs, warranting caution when interpreting differences between subscales.

### Methodological considerations

This study supports the use of the Swedish versions of the SCLS, SDS, and EPQ to evaluate SBL among undergraduate nursing students. However, several methodological limitations should be considered when interpreting the findings. First, the total number of eligible students was unknown because the data collection procedure was not implemented consistently. Owing partly to miscommunication during the study period, some teachers did not distribute the questionnaires to all eligible students as intended. Consequently, the response rate could not be calculated, and selection bias cannot be excluded.

Second, the original documentation from the cognitive interviews, including participants’ demographic information, was no longer available at the time of analysis because of organisational restructuring and personnel changes. This limits the transparency and reproducibility of this stage of the cultural adaptation process. Nevertheless, when the cognitive interviews were conducted, the research group reviewed the students’ responses and reflections and concluded that no further revisions to the translated instruments were required.

Third, pronounced ceiling effects were observed across all three instruments, particularly the SDS. Restricted response distributions may affect inter-item correlations and CFA estimates [41], while sparse lower response categories complicate ordinal estimation [42]. Nevertheless, ordinal CFA models could be estimated for all three instruments without collapsing response categories. The SDS model showed elevated SRMR (0.106), indicating residual misfit, while near-singular parameter covariance matrices in the SCLS and EPQ models warrant caution when interpreting ordinal parameter estimates and their standard errors. These limitations should be considered alongside the primary MLR results.

The ceiling effects may reflect genuinely positive experiences, particularly the perceived clinical relevance of simulation-based learning [43, 44]. Familiarity with instructors may also have contributed to positive evaluations, as facilitator–student relationships and psychological safety influence simulation experiences [45]. Conversely, familiarity may have discouraged critical evaluations.

Although ceiling effects do not necessarily indicate poor validity, they may limit the instruments’ ability to distinguish between highly positive evaluations and detect further improvements [46].

Finally, because the three instruments were administered to different student groups in different simulation contexts, differences in psychometric performance between instruments cannot be attributed solely to the instruments themselves.

## Conclusions

The findings provide initial psychometric evidence for the Swedish versions of the SCLS, SDS, and EPQ in undergraduate nursing education. The psychometric analyses provided partial support for the proposed factor structures, although suboptimal model fit and limitations in discriminant validity warrant caution when interpreting certain subscales. Further validation in other student populations and simulation contexts is recommended.

## Acknowledgments

We would like to express our sincere gratitude to all students who generously took the time to participate in this study by reflecting on and completing the instruments.

## Data Availability Statement

The datasets and R scripts underlying the findings presented in this study are publicly available through Figshare (https://doi.org/10.6084/m9.figshare.35131585). Demographic variables and information on previous healthcare experience were excluded from the publicly available datasets to minimise the risk of participant identification.

## Abbreviations

AVE: Average Variance Extracted
CFA: Confirmatory Factor Analyses
CFI: Comparative Fit Index
CR: Composite Reliability
CRM: Crisis Resource Management
EPQ: The Educational Practices Questionnaire
FIML: Full Information Maximum Likelihood
MLR: Maximum Likelihood with Robust standard errors
NEWS2: National Early Warning Score 2
NLN: The National League for Nursing
RMSEA: Robust Root Mean Square Error of Approximation
SBAR: Situation, Background, Assessment, and Recommendation
SBL: Simulation-based learning
SCLS: The Student Satisfaction and Self-Confidence in Learning Scale
SDS: The Simulation Design Scale
SRMR: Standardized Root Mean square Residual
TLI: Tucker–Lewis Index
WLSMV: Weighted least squares mean- and variance-adjusted

## Author Contributions

A.S: Conceptualization, Methodology, Writing – Original Draft Preparation

O.S: Data Curation, Formal Analysis, Writing – Review & Editing

H.A: Conceptualization, Methodology, Writing – Review & Editing

R.S: Investigation, Writing – Review & Editing

W.K: Methodology, Writing – Original Draft Preparation

## Notes

### Competing Interest Statement

The authors have declared no competing interest.

### Author Declarations

The study was conducted in accordance with the ethical principles outlined in the Declaration of Helsinki [39]. Under Swedish law, the Swedish Code of Statutes (Ethical Review of Research Involving Humans -SFS 2003:460) [40] formal ethical approval was not considered mandatory for this study, as the research involved voluntary questionnaire-based evaluations of educational simulation activities and did not involve the collection of sensitive personal data or interventions requiring ethical review. Prior to participation, all students were fully informed about the aims and nature of the study, and written informed consent was obtained from each participant. In addition, the study was reviewed and approved by the dean of the faculty.

